# Measuring Anxiety in Autistic Adults: Psychometric Performance and Measurement Invariance in the GAD-7

**DOI:** 10.64898/2026.12.02.26368924

**Authors:** Kelly M. Whaling, Micah Mazurek, Rachel L. Loftin

## Abstract

**Purpose:** This study examined the factor structure, internal consistency, and measurement comparability of the Generalized Anxiety Disorder-7 (GAD-7) among adults seeking telehealth psychotherapy who underwent an autism evaluation. Analyses focused on whether total scores and item-level functioning differed by autism diagnostic outcome, as well as across demographic and clinical subgroups within diagnosed clients.

**Methods:** Data were drawn from clients’ initial eligible GAD-7 completion. The primary sample comprised 3,471 adults who received an autism diagnosis and 484 who completed an evaluation without meeting criteria, while a subsequent replication sample included 7,406 and 1,194 clients, respectively. Dimensionality and cross-group score equivalence were evaluated via factor analysis and graded response modeling. Within the diagnosed group, exploratory subgroup analyses evaluated gender, age, race, and documented ADHD.

**Results:** A correlated two-factor model outperformed a unidimensional structure, with original-cohort alpha reaching .90 in both outcome groups. In the original sample, diagnosed adults averaged 1.45 points higher on the GAD-7. Holding estimated anxiety constant, expected total-score discrepancies between outcome groups were minimal: 0.04 points (95% CI -0.13 to 0.20) in the original cohort and 0.07 points (95% CI -0.04 to 0.17) in the later cohort. Item-level analyses revealed gender-based differential item functioning on the feeling-afraid item across both cohorts, and age-based differential item functioning on nervousness and trouble relaxing in the original cohort. Across age and racial groups, expected total-score differences remained below 0.24 points. Estimates for recorded ADHD in the later cohort shifted direction depending on the anchor set selected.

**Conclusion:** The GAD-7 total score can be used to capture self-reported anxiety symptoms in this clinical population, but more research is needed on clinical cutoffs and responsiveness, item-level responses should be interpreted with clinical context, and the somatic subscale is not supported for standalone use. Future studies should investigate clinical cutoffs, sensitivity to treatment change, and score validity among nonspeaking autistic adults and those with diverse communication and support needs.

## Psychometric Evaluation of the GAD-7 in Adults Assessed for Autism and Participating in Telehealth Psychotherapy

Accurate self-report measurement of anxiety severity is necessary for screening, treatment planning, and outcome monitoring in autistic adults, who report substantially more anxiety than non-autistic adults and consistently identify anxiety as a priority for research and clinical care (Hollocks et al., 2019; Lopez-Arvizu & Muniz, 2026). The Generalized Anxiety Disorder-7 (GAD-7; Spitzer et al., 2006) is widely used in primary care, psychotherapy, digital mental health, and measurement-based care. Its seven items assess nervousness, difficulty controlling worry, excessive worry, trouble relaxing, restlessness, irritability, and fear that something awful might happen during the prior 2 weeks. In general adult populations, a score of 10 or higher is commonly used as a screening threshold, although diagnostic performance varies across settings and populations (O’Connor et al., 2023).

Although growing, autism-specific criterion evidence remains limited. Mournet et al. (2025) found that the GAD-7 distinguished any anxiety diagnosis well in 29 autistic adults, but discriminated generalized anxiety disorder itself less strongly. Stanford et al. (2026) reported a pooled coefficient alpha of .91 across autistic-adult samples without co-occurring intellectual disability, and Robeson et al. (2024) supported measurement invariance across autistic and non-autistic college students. These findings are encouraging, but structural validity, conditional precision, demographic fairness, and repeated-administration interpretability in routine clinical care require further investigation.

Autistic adults may experience and describe anxiety in the context of intolerance of uncertainty, sensory overload, alexithymia, and interoceptive differences (Hwang et al., 2020; Oakley et al., 2022; Williams et al., 2023). Because these experiences could shape how GAD-7 items are interpreted, it is unclear whether the items contribute equally across worry, relaxation, restlessness, irritability, and catastrophic anticipation content, or whether some items function differently for autistic respondents.

Autism-specific measures, including the Anxiety Scale for Autism-Adults, assess a broader range of autism-relevant anxiety experiences (Rodgers et al., 2020). Broader measures such as the Depression Anxiety Stress Scales-21 also have supporting evidence in autistic adults (Park et al., 2020). The GAD-7 nevertheless remains embedded across numerous clinical and administrative workflows, from measurement-based psychotherapy outcomes to primary care and psychiatric visits, spanning disciplines and care settings. This creates a practical need to determine whether its total score is defensible in the settings where it is already used.

General-population research often supports a single GAD-7 factor, although correlated cognitive-emotional and somatic or activation factors have also fit well (Moreno et al., 2019; Moriana et al., 2022). This may be especially relevant for autistic adults because restlessness, irritability, and difficulty relaxing can reflect anxiety, sensory overload, sleep disruption, attention-related activation, or baseline regulatory differences. Strong internal consistency alone cannot establish a sufficiently coherent general construct or comparable score meaning across groups, and as such, the factor structure of the GAD-7 and measurement invariance in this population require direct examination. In autistic and nonautistic college students grouped by self-report, Robeson et al. (2024) found similar factor loadings but different intercepts for nervousness, trouble relaxing, and fear of something awful happening.

The overarching question was whether the GAD-7 total score can summarize self-reported anxiety severity in adults assessed for autism and receiving telehealth psychotherapy. We addressed five research questions:

RQ1. Do the factor structure and reliability of the GAD-7 support interpreting its total score and somatic subscale?

RQ2. Which GAD-7 items contribute most to measurement precision in the original cohort?

RQ3. How do GAD-7 scores relate to depressive symptoms, coping, and wellbeing, and how well do they distinguish clients with and without anxiety codes recorded in their treatment plans?

RQ4. Do GAD-7 items and total scores function similarly for clients diagnosed with autism and clients who completed the same assessment without receiving a diagnosis? In exploratory comparisons among diagnosed clients, does score functioning vary by gender, age, race, or recorded ADHD?

RQ5. How are GAD-7 scores distributed at the first eligible check-in, and what reference percentiles describe scores among adults receiving psychotherapy at this practice?

The study was designed to help clinicians interpret GAD-7 scores in psychotherapy with autistic adults. We evaluated whether the same total score reflects a similar level of anxiety across autism assessment outcomes and whether individual items function differently by gender, age, race, or recorded ADHD among clients diagnosed with autism.

## Methods

### Design and Clinical Setting

This retrospective psychometric evaluation used routine clinical records from two nonoverlapping cohorts of adults receiving autism-adapted telehealth psychotherapy. The original cohort covered May 1, 2025, through March 31, 2026, and the later replication cohort covered April 1 through October 31, 2026. The study examined the reliability and structure of GAD-7 scores, their associations with other clinical measures, and the comparability of score interpretation by autism assessment outcome. The US practice offered adult autism assessment and individual video psychotherapy. Clients entered through routine intake and attended 45- or 60-minute appointments in which clinicians adapted cognitive behavioral and other evidence-based approaches to their needs.

A practice-wide summary of 16,328 referrals listed internet search (38.7%), social media (43.5%), family or friends (8.1%), and medical providers (1.9%); other categories accounted for approximately 8%. Most clients used in-network insurance for assessment (43,328 of 46,994, 92.2%) and psychotherapy (18,510 of 19,248, 96.2%). Self-pay accounted for 6.2% of assessments (*n* = 2,906) and 2.8% of psychotherapy clients (*n* = 542). The sample represented 28 states.

### Participants and Cohort Characteristics

Eligible records contained complete item-level GAD-7 and PHQ-9 responses associated with a qualifying psychotherapy appointment. The first eligible check-in per day was retained, and each client’s first eligible check-in during the observation window was used for person-level analyses (Supplementary Table S1). This defined the first observed assessment within the study period; it did not necessarily coincide with psychotherapy intake.

The primary comparison included clients who completed an autism assessment through the practice and had a documented outcome. Those who received an autism diagnosis formed the diagnosed group; those who completed the assessment without meeting diagnostic criteria formed the assessed but not diagnosed group. Both groups underwent the same structured telehealth assessment. Licensed psychologists generally conducted two 90-minute interviews using a structured protocol covering DSM-5-TR autism criteria, supported by observation, questionnaires, and collateral information when available.

In a separate published study of a sample of 100 adults who communicate primarily through speech (Author, 2026a), clinician classification agreed with a blinded reviewer using largely the same materials in 86.0% of cases (95% CI 77.9% to 91.5%; κ = .684, 95% CI .531 to .836). Demographic characteristics and treatment-plan availability were summarized by assessment outcome.

### Measures

The GAD-7 assesses anxiety symptoms over the preceding 2 weeks using seven items scored from 0 (not at all) to 3 (nearly every day). Totals range from 0 to 21, with conventional severity bands of 0–4, 5–9, 10–14, and 15–21 (Spitzer et al., 2006). The PHQ-9 uses the same recall period and response categories, with totals ranging from 0 to 27 (Kroenke et al., 2001). Concurrent single-item ratings assessed coping with stress and emotional challenges (1–7) and overall wellbeing (0–10).

International Classification of Diseases, Tenth Revision, Clinical Modification (ICD-10-CM) codes were obtained from available treatment plans. Analyses considered generalized anxiety disorder (F41.1), any anxiety disorder, depressive disorders, dysthymia, and attention-deficit/hyperactivity disorder (ADHD). Absence of a code was distinguished from absence of a treatment plan. These codes reflected routine clinical documentation and were not independently ascertained diagnoses.

### Data Screening and Observed Scores

Preliminary data screening evaluated identifier uniqueness, item completeness, allowable response values, and agreement between recalculated and recorded total scores. Response-pattern screening identified identical nonzero item responses, squared Mahalanobis distance beyond the chi-square reference at *p* < .001, or standardized person fit of *Zh* < −2. The primary analyses retained all eligible clients. Sensitivity analyses repeated score and reliability summaries after excluding flagged response patterns and, separately, all-zero responses to evaluate the influence of these patterns on the findings (Supplementary Table S2).

First eligible GAD-7 scores were summarized by assessment outcome using means, standard deviations (*SDs*), severity bands, item distributions, and floor and ceiling percentages. Floor or ceiling percentages above 15% were treated as potentially important. Welch *t* tests and Hedges *g* with 95% CIs compared total scores, and item comparisons used Benjamini–Hochberg adjustment across seven tests (Benjamini & Hochberg, 1995). Empirical reference percentiles were defined by the first observed score whose cumulative proportion reached the target. These percentiles describe scores within the treatment-seeking sample and were not interpreted as population norms or diagnostic thresholds.

### Reliability and Factor Structure

Reliability and factor analyses evaluated whether the seven items supported interpretation of a total score and whether the somatic items contained sufficient unique reliable variance to support separate interpretation. Reliability estimates included raw alpha, ordinal alpha and Schmid–Leiman indices based on polychoric correlations, and marginal and sum-score reliability from graded response models. The alpha-based standard error of measurement was calculated as the group *SD* multiplied by √(1 − alpha). Bifactor-(S−1) models specified one symptom domain as the reference factor and a specific factor representing variance in the remaining domain beyond the reference domain (Eid et al., 2017). Omega hierarchical (ωH) summarized the proportion of total-score variance attributable to the reference factor; omega hierarchical subscale (ωHS) summarized the proportion of subscale variance attributable to the specific factor (Rodriguez et al., 2016).

Factorability was evaluated using the Kaiser–Meyer–Olkin statistic and Bartlett test. Parallel analysis used minimum-residual extraction and polychoric correlations, comparing observed eigenvalues with the 95th percentile from 500 reference datasets generated using resampled item marginals or simulated normal data. Ordinal confirmatory factor analysis (CFA) used weighted least squares with mean and variance adjustment (WLSMV) and theta parameterization. Models specified one factor, two correlated factors (cognitive-emotional: items 1–3 and 7; somatic: items 4–6), versions allowing an item 2–3 residual covariance, and bifactor-(S−1) structures. Post hoc models combining both assessment groups evaluated fit with and without the worry-item covariance in each cohort. Model fit and solution admissibility were considered together (Xia & Yang, 2019).

### Item Response Models

Unidimensional graded response models were used to characterize item performance and the contribution of individual symptoms to measurement precision. The models estimated item discrimination, response thresholds, test information, and marginal reliability. Item information shares summarized how much of the estimated test information was contributed by each item, with particular attention to the two closely related worry items (Supplementary Table S6).

### Associations With Other Measures and Treatment Plan Codes

Associations with concurrent measures provided evidence about the clinical meaning of GAD-7 totals. Pearson correlations described their relationships with PHQ-9 totals and single-item coping and wellbeing ratings. Exploratory areas under the receiver operating characteristic curve (AUCs), with DeLong confidence intervals, evaluated how well GAD-7 totals distinguished clients with and without recorded treatment-plan anxiety codes (DeLong et al., 1988). Because plans could have been recorded after the first check-in, sensitivity analyses restricted these comparisons to clients whose earliest plan started on or before that check-in. These analyses concerned routine clinical documentation rather than an independent diagnostic reference standard.

### Measurement Invariance and Differential Functioning

Measurement comparability was evaluated using complementary ordinal factor and item response approaches. Ordinal invariance analyses tested whether progressively constraining item parameters across assessment outcomes materially altered model fit. The configural model specified two correlated factors and the item 2–3 residual covariance in both cohorts. Using Wu and Estabrook’s (2016) identification, successive models constrained thresholds, loadings, latent-response intercepts, and residual variances. Scaled chi-square difference tests were interpreted alongside changes in the comparative fit index (CFI) and root mean square error of approximation (RMSEA). Chen’s (2007) change-in-fit criteria were developed for continuous indicators and were used descriptively with WLSMV.

Multiple-group graded response models assessed differential item functioning (DIF) using likelihood-ratio tests, iterative anchor purification, and Benjamini–Hochberg adjustment. The adjusted criterion for DIF was a Benjamini–Hochberg-adjusted *p* value below .05. Slopes and thresholds were constrained equal across groups for the three candidate anchor items with the largest unadjusted *p* values (Meade & Wright, 2012). Anchors were selected separately in each cohort.

Signed differential test functioning (DTF) was the average expected total-score difference between groups at the same latent anxiety level (θ); unsigned DTF was the average absolute difference. Both were weighted by the pooled empirical posterior distribution of θ (Terluin et al., 2018). Positive values indicated higher expected scores in the diagnosed group. For the four contrasts in Table 4, 95% CIs for signed DTF were the 2.5th and 97.5th percentiles of 4,000 Monte Carlo draws based on the estimated parameter covariance matrix (Chalmers et al., 2016).

The 95th percentile of unsigned DTF draws provided a one-sided 95% upper bound. Exploratory DTF and item-score differences were reported with 90% CIs; rest-score regression estimates used 95% CIs. A 1-point descriptive benchmark, equivalent to one response-category step on one item, was selected post hoc.

### Latent Anxiety and Model Implied Score Differences

Post hoc multiple-group graded response models examined whether observed group differences were primarily associated with differences in latent anxiety or item functioning. Models used the full-cohort anchor sets in Table 4. The latent mean and variance were fixed at 0 and 1 in the assessed but not diagnosed group and estimated in the diagnosed group. Latent mean differences were expressed in *SD* units of the assessed but not diagnosed group, with 95% Wald CIs.

The model-implied total-score difference was partitioned into a latent-distribution component and an item-functioning component. The latter averaged differences between the groups’ expected-score functions over the diagnosed group’s estimated latent distribution. The remainder represented the contribution of differences in the latent distributions. This weighting differed from the pooled posterior weighting used for signed DTF. The difference between the observed and model-implied score gaps was also reported (Supplementary Table S14).

### Sensitivity to Assessment Timing and Comparison Group

Assessment timing was examined because some clients completed their first eligible check-in before their assessment report was available. The timing subsets were restricted to clients whose report was dated on or before that check-in. Ordinal invariance was evaluated in both cohorts, and graded response model DIF and DTF were evaluated in the original timing subset. A post hoc proportional-odds regression compared observed totals in the later timing subset.

A separate post hoc analysis used common anchors 2, 4, and 7 in both full cohorts and both timing subsets. Expected total-score differences were averaged over 500 evenly spaced θ values from −3 to 3. Confidence intervals were not computed for these uniformly weighted estimates. An additional original-cohort comparison contrasted diagnosed clients with clients who had no record of an autism assessment through the practice (Table 4 and Supplementary Tables S9 and S14).

### Exploratory Item and Subgroup Analyses

Within diagnosed clients, exploratory DIF and DTF analyses examined gender, age, race, and treatment-plan ADHD codes. Age was divided at the median of the original diagnosed group. The later-cohort ADHD comparison was estimated with both locally selected anchors and the original-cohort anchors. Sleep comparisons used PHQ-9 sleep-item scores of 2–3 versus 0–1.

Additional analyses examined feeling afraid that something awful might happen (item 7). Proportional-odds models and logistic models of any endorsement conditioned on the sum of the other six items, termed the rest score. Expected-score and endorsement-probability differences were summarized at selected rest scores, providing an alternative description of item 7 differences conditional on the remaining anxiety symptoms (Supplementary Table S12).

### Simulation of DIF Detection and DTF Interval Coverage

A Monte Carlo simulation evaluated the sensitivity of the DIF tests and the coverage of signed DTF intervals at the original group sizes. Twenty replications per condition considered no DIF, small and large uniform shifts, and slope differences. Outcomes were item-level DIF detection and coverage of nominal 90% CIs for signed DTF (Supplementary Table S11).

### Software

Analyses were conducted in R using lavaan (Rosseel, 2012), semTools (Jorgensen et al., 2026), psych (Revelle, 2026), mirt (Chalmers, 2012), MASS (Venables & Ripley, 2002), and pROC (Robin et al., 2011). Supplementary Table S3 lists software versions.

## Results

### Participants and Cohort Characteristics

The original cohort included 5,077 clients with 10,766 check-ins, and the later cohort included 10,579 clients with 21,759 check-ins. No client contributed to both cohorts. In the original cohort, 3,471 clients (68.4%) received an autism diagnosis through the practice and 484 (9.5%) completed the assessment without meeting diagnostic criteria. Corresponding later-cohort counts were 7,406 (70.0%) and 1,194 (11.3%). Both cohorts comprised clients receiving psychotherapy and these proportions do not estimate the practice’s diagnostic rate.

The remaining original-cohort clients reported a prior outside assessment (*n* = 41), had an incomplete assessment request (*n* = 507), had no record of an assessment through the practice (*n* = 572), or had a completed assessment with a missing outcome (*n* = 2). Table 1 and Fig. 1 summarize cohort composition.

**Table 1.**
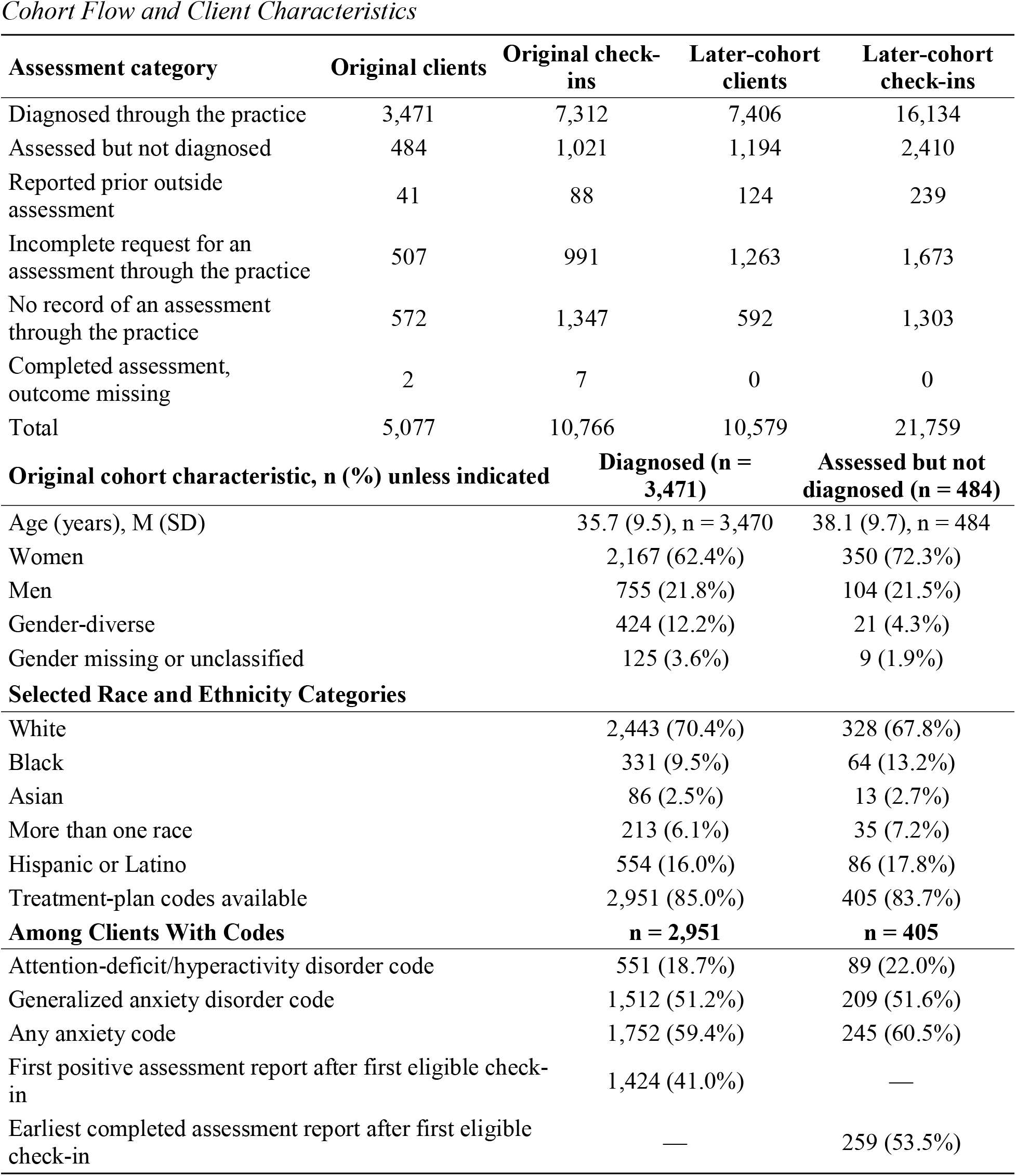
Cohort Flow and Client Characteristics.

| **Assessment category** | **Original clients** | **Original check-ins** | **Later-cohort clients** | **Later-cohort check-ins** |
|---|---|---|---|---|
| Diagnosed through the practice | 3,471 | 7,312 | 7,406 | 16,134 |
| Assessed but not diagnosed | 484 | 1,021 | 1,194 | 2,410 |
| Reported prior outside assessment | 41 | 88 | 124 | 239 |
| Incomplete request for an assessment through the practice | 507 | 991 | 1,263 | 1,673 |
| No record of an assessment through the practice | 572 | 1,347 | 592 | 1,303 |
| Completed assessment, outcome missing | 2 | 7 | 0 | 0 |
| Total | 5,077 | 10,766 | 10,579 | 21,759 |
| **Original cohort characteristic, n (%) unless indicated** |  |  | **Diagnosed (n = 3,471)** | **Assessed but not diagnosed (n = 484)** |
| Age (years), M (SD) |  |  | 35.7 (9.5), n = 3,470 | 38.1 (9.7), n = 484 |
| Women |  |  | 2,167 (62.4%) | 350 (72.3%) |
| Men |  |  | 755 (21.8%) | 104 (21.5%) |
| Gender-diverse |  |  | 424 (12.2%) | 21 (4.3%) |
| Gender missing or unclassified |  |  | 125 (3.6%) | 9 (1.9%) |
| **Selected Race and Ethnicity Categories** |  |  |  |  |
| White |  |  | 2,443 (70.4%) | 328 (67.8%) |
| Black |  |  | 331 (9.5%) | 64 (13.2%) |
| Asian |  |  | 86 (2.5%) | 13 (2.7%) |
| More than one race |  |  | 213 (6.1%) | 35 (7.2%) |
| Hispanic or Latino |  |  | 554 (16.0%) | 86 (17.8%) |
| Treatment-plan codes available |  |  | 2,951 (85.0%) | 405 (83.7%) |
| **Among Clients With Codes** |  |  | **n = 2,951** | **n = 405** |
| Attention-deficit/hyperactivity disorder code |  |  | 551 (18.7%) | 89 (22.0%) |
| Generalized anxiety disorder code |  |  | 1,512 (51.2%) | 209 (51.6%) |
| Any anxiety code |  |  | 1,752 (59.4%) | 245 (60.5%) |
| First positive assessment report after first eligible check-in |  |  | 1,424 (41.0%) | — |
| Earliest completed assessment report after first eligible check-in |  |  | — | 259 (53.5%) |

**Fig. 1.**
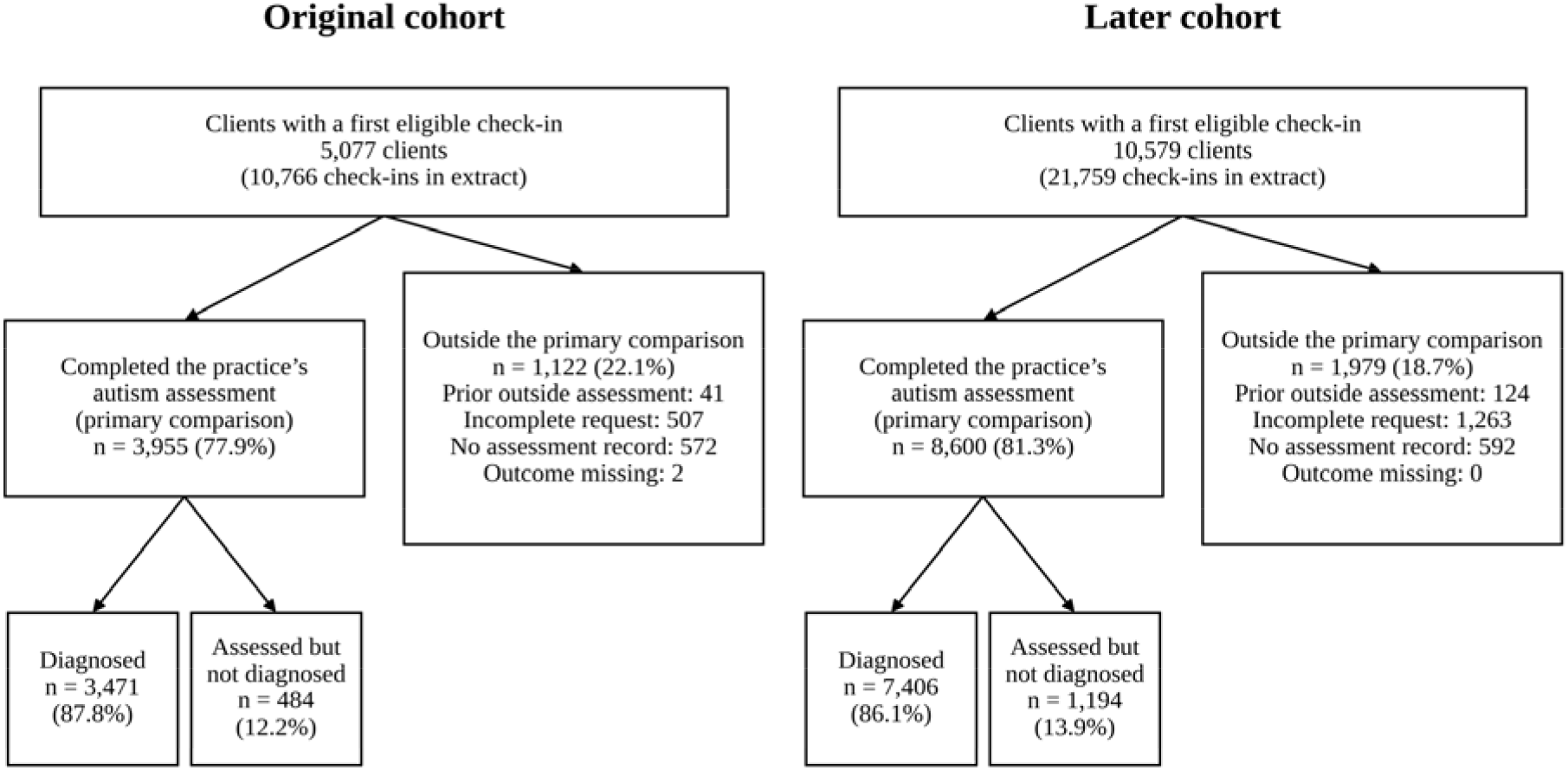
Cohort flow and assessment groups at the first eligible check-in. Check-ins were concurrent GAD-7 and PHQ-9 administrations

In the original cohort, diagnosed clients were younger than clients assessed but not diagnosed (*M* = 35.7 years, *SD* = 9.5, versus *M* = 38.1 years, *SD* = 9.7). Women comprised 62.4% and 72.3% of these groups, and gender-diverse clients comprised 12.2% and 4.3%. In the later cohort, women comprised 66.8% and 71.0% of the two groups. Treatment-plan codes were available for 85.0% and 83.7% of the original-cohort groups. Table 1 provides the original-cohort demographic characteristics by assessment outcome.

### Data Screening and Observed Scores

First eligible GAD-7 scores were higher among diagnosed clients in both cohorts. In the original cohort, the mean total was 9.03 (*SD* = 5.59) among diagnosed clients and 7.58 (*SD* = 5.35) among clients assessed but not diagnosed, a difference of 1.45 points (95% CI 0.94 to 1.96; Hedges *g* = 0.26, 95% CI 0.17 to 0.36). The corresponding mean difference in the later cohort was 1.05 points.

The original-cohort score distributions indicated that elevated anxiety was common in both assessment groups. Totals of 10 or higher were recorded for 1,457 diagnosed clients (42.0%) and 145 clients assessed but not diagnosed (30.0%). Median totals were 8 and 6, the 75th percentiles were 13 and 11, and the 95th percentiles were 19 and 18, respectively. The group difference extended across the seven symptoms: all item means were higher among diagnosed clients after Benjamini–Hochberg adjustment, with differences ranging from 0.11 points for feeling afraid to 0.29 points for trouble relaxing (Table 2).

**Table 2.** GAD-7 Score Distributions, Item Means, and Percentiles.

| **GAD-7 Score or Pattern** | **All original clients** | **Diagnosed** | **Assessed but not diagnosed** |  |
|---|---|---|---|---|
| Mean (SD) | 8.80 (5.61) | 9.03 (5.59) | 7.58 (5.35) |  |
| Median (range) | 8 (0–21) | 8 (0–21) | 6 (0–21) |  |
| Score 0–4, n (%) | 1,304 (25.7%) | 840 (24.2%) | 150 (31.0%) |  |
| Score 5–9, n (%) | 1,731 (34.1%) | 1,174 (33.8%) | 189 (39.0%) |  |
| Score 10–14, n (%) | 1,096 (21.6%) | 781 (22.5%) | 79 (16.3%) |  |
| Score 15–21, n (%) | 946 (18.6%) | 676 (19.5%) | 66 (13.6%) |  |
| **Response Patterns (May Overlap)** |  |  |  |  |
| All items scored 0, n (%) | 209 (4.12%) | 120 (3.46%) | 29 (5.99%) |  |
| Total score of 21, n (%) | 163 (3.21%) | 117 (3.37%) | 7 (1.45%) |  |
| Identical nonzero response to all items, n (%) | 341 (6.72%) | 236 (6.80%) | 29 (5.99%) |  |
| **GAD-7 Item** | **Diagnosed** | **Assessed but not diagnosed** | **Difference (95% CI)** | **Benjamini–Hochberg Adjusted p** |
| Item 1 nervousness | 1.56 | 1.39 | 0.18 (0.09 to 0.27) | < .001 |
| Item 2 uncontrollable worry | 1.29 | 1.05 | 0.24 (0.15 to 0.34) | < .001 |
| Item 3 excessive worry | 1.40 | 1.18 | 0.22 (0.12 to 0.31) | < .001 |
| Item 4 trouble relaxing | 1.49 | 1.19 | 0.29 (0.20 to 0.39) | < .001 |
| Item 5 restlessness | 0.96 | 0.74 | 0.22 (0.14 to 0.31) | < .001 |
| Item 6 irritability | 1.37 | 1.18 | 0.19 (0.10 to 0.28) | < .001 |
| Item 7 fear of something awful | 0.95 | 0.85 | 0.11 (0.01 to 0.20) | .030 |
| **Empirical Percentile** | **Diagnosed** | **Assessed but not diagnosed** | **All clients** |  |
| 25th | 5 | 4 | 4 |  |
| 50th | 8 | 6 | 8 |  |
| 75th | 13 | 11 | 13 |  |
| 90th | 17 | 16 | 17 |  |
| 95th | 19 | 18 | 19 |  |

Floor and ceiling percentages were below the 15% criterion in both original-cohort groups. Among diagnosed clients and clients assessed but not diagnosed, respectively, 3.5% and 6.0% scored 0, and 3.4% and 1.4% scored 21. Overall, 559 of 5,077 clients (11.0%) met at least one response-pattern criterion. Excluding flagged patterns reduced the mean difference from 1.45 to 1.37 points and changed alpha among diagnosed clients from .901 to .897. Excluding only all-zero responses yielded a mean difference of 1.29 points and alpha of .891 (Supplementary Table S2).

### Reliability and Factor Structure

Reliability estimates indicated high internal consistency, with similar values across assessment outcomes in each cohort. Raw alpha was .901 among diagnosed clients and .900 among clients assessed but not diagnosed in the original cohort, compared with .893 and .892 in the later cohort. Original-cohort alpha-based standard errors of measurement were 1.76 and 1.69 points. The bifactor-(S−1) models further distinguished variance associated with the cognitive-emotional reference domain from variance specific to the somatic items. With that reference domain, ωH for the total was .879 and .890, whereas somatic ωHS was .195 and .175. The somatic items contributed comparatively little reliable variance beyond the reference domain.

Schmid–Leiman ωH estimates were lower, at .817 and .799 (Table 3 and Supplementary Table S4).

**Table 3.** GAD-7 Reliability by Assessment Group.

| **Index** | **Diagnosed (n = 3,471)** | **Assessed but not diagnosed (n = 484)** |
|---|---|---|
| Raw alpha | .901 | .900 |
| Standardized alpha | .901 | .899 |
| Graded response sum-score reliability | .905 | .903 |
| Ordinal alpha (polychoric) | .925 | .924 |
| Schmid–Leiman omega total (polychoric) | .940 | .939 |
| Schmid–Leiman omega hierarchical (polychoric) | .817 | .799 |
| Schmid–Leiman explained common variance (polychoric) | .805 | .787 |
| Mean inter-item Pearson correlation | .564 | .560 |
| **Bifactor-(S−1) Model: Cognitive-Emotional Reference** |  |  |
| Bifactor-(S−1) omega total | .916 | .923 |
| Bifactor-(S−1) omega hierarchical (ωH) | .879 | .890 |
| Somatic subscale omega total | .822 | .813 |
| Somatic omega hierarchical subscale (ωHS) | .195 | .175 |

Structural analyses supported a correlated two-factor representation over a single-factor model in both original-cohort groups. Both parallel-analysis procedures retained two factors under the 95th-percentile criterion, with Kaiser–Meyer–Olkin values of .91 and .88 and Bartlett tests of *p* < .001. In ordinal CFA, replacing the one-factor model with the correlated cognitive-emotional and somatic model reduced RMSEA from .129 to .075 among diagnosed clients and from .114 to .076 among clients assessed but not diagnosed.

Allowing residual covariance between the two worry items further improved fit among diagnosed clients, reducing RMSEA from .075 to .062. The same modification did not improve RMSEA among clients assessed but not diagnosed (.076 to .078). With the covariance included, CFI was .998 and .997 and SRMR was .019 and .029, respectively. In models combining both assessment groups, the covariance reduced RMSEA from .074 to .063 in the original cohort and from .068 to .059 in the later cohort. The later cohort’s group-specific two-factor models without the covariance had a factor correlation of .849 in each group, indicating substantial overlap between the two symptom domains (Supplementary Tables S4 and S5).

### Item Response Models

In the original-cohort unidimensional graded response models, the two worry items accounted for most of the estimated test information: 59.8% among diagnosed clients and 63.2% among clients assessed but not diagnosed. Among diagnosed clients, discrimination ranged from 1.41 for restlessness to 5.35 for uncontrollable worry. Marginal reliability was .909 and .902 in the two groups (Supplementary Table S6).

### Associations With Other Measures and Treatment Plan Codes

GAD-7 totals showed substantial convergence with depressive symptoms and moderate associations with the concurrent coping and wellbeing ratings. In the original cohort, correlations with PHQ-9 totals were .707 among diagnosed clients and .742 among clients assessed but not diagnosed. Correlations were negative for both coping (−.547 and −.586) and wellbeing (−.441 and −.375), indicating that higher reported anxiety was associated with poorer coping and wellbeing in both groups (Supplementary Table S7).

GAD-7 totals showed limited discrimination between clients with and without a treatment-plan anxiety code. Among the 3,356 clients in the two original-cohort groups with treatment-plan codes, 1,721 (51.3%) had a generalized anxiety disorder code. The AUC for this code was .557 (95% CI .537 to .578) among diagnosed clients and .543 (95% CI .487 to .599) among clients assessed but not diagnosed. For any anxiety code, corresponding AUCs were .553 and .556. Restricting the analysis to treatment plans started on or before the first check-in yielded AUCs from .521 to .573 (Supplementary Table S7).

### Measurement Invariance and Differential Functioning

The ordinal invariance analyses showed little deterioration in fit as item parameters were constrained across assessment outcomes. Successive constraints on thresholds, loadings, intercepts, and residual variances changed CFI by .0005 or less at each step. None of the scaled chi-square difference tests reached significance: *p* values were .191, .731, .398, and .523 in the original cohort and .728, .821, .066, and .219 in the later cohort (Supplementary Table S8).

The graded response models likewise indicated small expected total-score differences between assessment groups at the same latent anxiety level. Signed DTF was +0.039 points in the original cohort (95% CI −0.128 to 0.204), using anchor items 2, 3, and 6, and +0.069 points in the later cohort (95% CI −0.039 to 0.174), using items 2, 4, and 7. Both intervals included zero. One-sided 95% upper bounds for unsigned DTF were 0.206 and 0.170 points, respectively. No item met the adjusted DIF criterion in either full cohort (Table 4 and Supplementary Tables S9 and S10). Figure 2 shows the expected totals and diagnosed-minus-comparison differences across latent anxiety levels.

**Table 4.** Differential Test Functioning by Cohort and Assessment Outcome.

| **Contrast (Diagnosed Minus Comparison)** | **n, diagnosed / comparison** | **Anchors** | **Signed Differential Test Functioning [95% CI]** |
|---|---|---|---|
| Original full cohort | 3,471 / 484 | 2, 3, 6 | +0.039 [−0.128, 0.204] |
| Later full cohort | 7,406 / 1,194 | 2, 4, 7 | +0.069 [−0.039, 0.174] |
| Original timing subset | 2,047 / 225 | 1, 3, 7 | +0.233 [−0.035, 0.480] |
| Original diagnosed versus no assessment record | 3,471 / 572 | 1, 2, 7 | +0.368 [0.210, 0.518] |

**Fig. 2.**
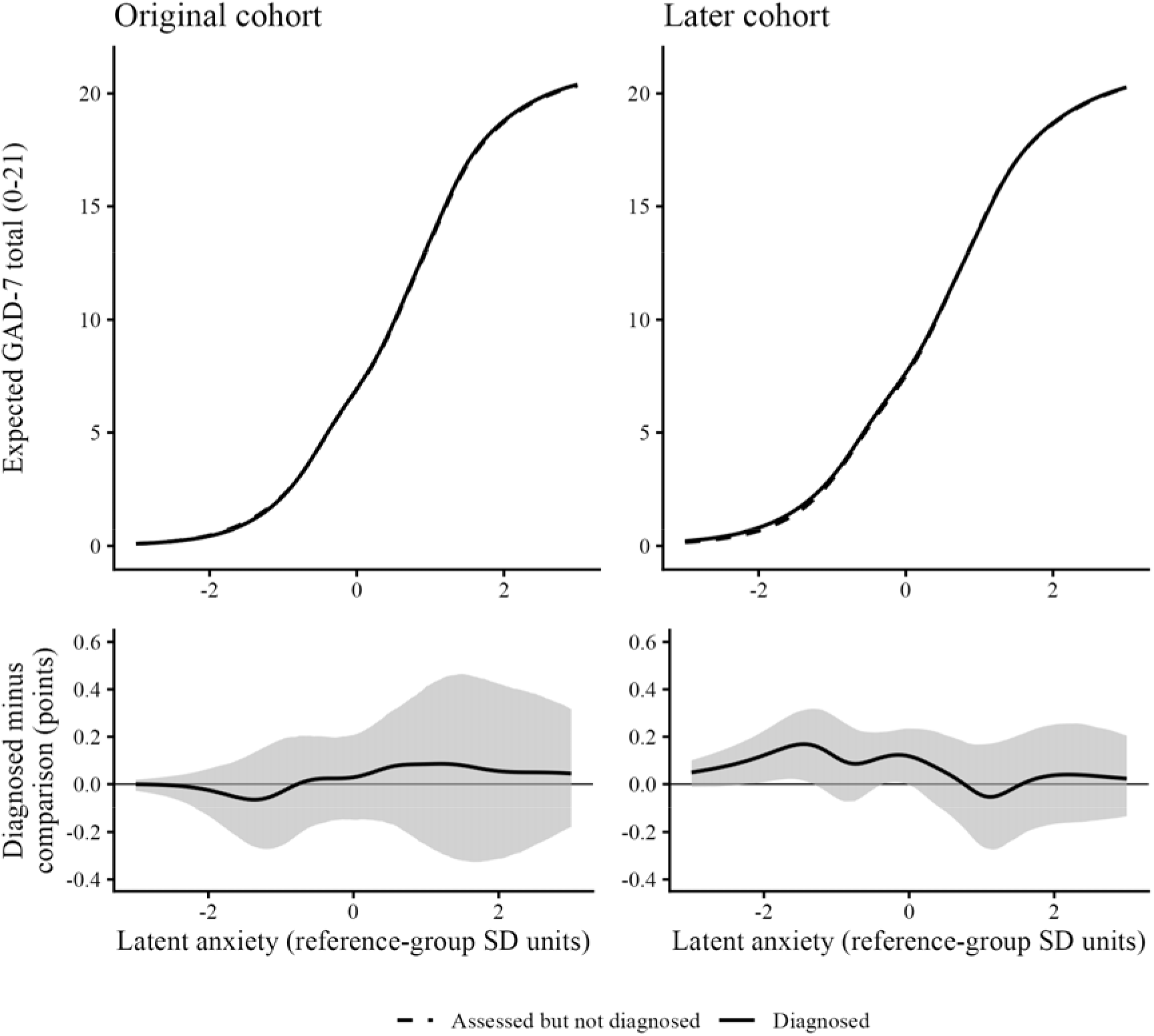
Expected GAD-7 totals and diagnosed-minus-comparison differences by latent anxiety

### Latent Anxiety and Model Implied Score Differences

Diagnosed clients had higher estimated latent anxiety than clients assessed but not diagnosed. With the Table 4 anchors, the latent mean difference was 0.245 *SD* in the original cohort (95% CI 0.154 to 0.337) and 0.177 *SD* in the later cohort (95% CI 0.108 to 0.247), expressed in *SD* units of the assessed but not diagnosed group.

The decomposition of model-implied scores attributed most of the between-group difference to the latent anxiety distributions. In the original cohort, the latent-distribution component accounted for 1.25 GAD-7 points and the item-functioning component for 0.05 points; the corresponding later-cohort components were 0.91 and 0.07 points. The original item-functioning component differed from signed DTF (+0.039) because the decomposition used the diagnosed group’s latent distribution rather than the pooled posterior distribution. The models did not reproduce the full observed differences: calculated before rounding, the model-implied gaps were 0.15 and 0.08 points smaller than the observed gaps (Supplementary Table S14).

### Sensitivity to Assessment Timing and Comparison Group

In the original cohort, assessment reports were dated on or before the first check-in for 2,047 diagnosed clients (59.0%) and 225 clients assessed but not diagnosed (46.5%). These clients had lower first-check-in scores than clients whose reports came later in both assessment groups. With anchors 1, 3, and 7, signed DTF was +0.233 points (95% CI −0.035 to 0.480). Trouble relaxing met the adjusted DIF criterion, and the threshold invariance test gave *p* = .015 (Table 4 and Supplementary Tables S8–S10).

The later timing subset included 3,358 diagnosed clients (45.3%) and 309 clients assessed but not diagnosed (25.9%). Mean totals were 8.83 and 7.69, respectively (proportional odds ratio 1.45, 95% CI 1.19 to 1.78). Successive ordinal invariance tests gave *p* values of .465, .607, .675, and .624 (Supplementary Tables S8 and S13).

Sensitivity to anchors and weighting was more apparent in the original timing subset than in the full cohorts. With common anchors 2, 4, and 7 and uniform weighting from θ = −3 to 3, signed DTF was +0.056 points in the original full cohort and +0.070 points in the later full cohort. These estimates differed from the primary full-cohort estimates by less than 0.02 points. The corresponding timing-subset estimates were −0.063 and +0.111 points. The original timing-subset estimate changed sign when both anchors and weighting were changed; the contributions of those two changes could not be separated. Confidence intervals were not computed for the uniformly weighted estimates (Supplementary Table S14).

The definition of the comparison group also affected the estimated score displacement. When the 3,471 diagnosed clients in the original cohort were compared with 572 clients who had no record of an autism assessment through the practice, signed DTF was +0.368 points (95% CI 0.210 to 0.518; anchors 1, 2, and 7). This was larger than the estimate obtained when both groups had completed the same assessment (Table 4).

### Exploratory Item and Subgroup Analyses

Among diagnosed clients, expected scores on feeling afraid (item 7) were higher for men than for women by 0.131 points in the original cohort (90% CI 0.079 to 0.183) and 0.056 points in the later cohort (90% CI 0.017 to 0.095). Differences between gender-diverse clients and women were 0.149 points (90% CI 0.085 to 0.214) and 0.123 points (90% CI 0.077 to 0.171), respectively. In the later cohort, men also had higher expected scores for restlessness (+0.104 points, adjusted *p* < .001) and lower expected scores for excessive worry (−0.030 points, adjusted *p* = .027; Supplementary Table S10).

Item 7 did not meet the adjusted DIF criterion by assessment outcome. Although diagnosed clients had a higher observed item mean in the original cohort (+0.106 points), the expected difference at the same latent anxiety level was −0.087 points (90% CI −0.152 to −0.022; adjusted *p* = .357). The interval describes the average expected-score difference, whereas the adjusted *p* value comes from the item-level likelihood-ratio test. In the rest-score analyses, the expected item-score difference at a rest score of 9 was −0.109 points (95% CI −0.203 to −0.017), and the difference in probability of any endorsement was −1.0 percentage point (95% CI −6.9 to 5.3; Supplementary Tables S10 and S12).

Among diagnosed clients in the original cohort, signed DTF was −0.235 points for clients younger than 35 relative to those aged 35 or older (90% CI −0.382 to −0.090). Nervousness and trouble relaxing met the age-related DIF criterion. Relative to White clients, signed DTF was +0.233 points for Black clients (90% CI 0.014 to 0.460) and −0.221 points for clients reporting more than one race (90% CI −0.432 to −0.003; Supplementary Tables S9 and S10).

The direction of the ADHD-code difference depended on cohort and anchor selection. For diagnosed clients with versus without an ADHD code, signed DTF was −0.147 points in the original cohort (90% CI −0.288 to −0.010; anchors 3, 5, and 6). The later-cohort estimate was +0.108 points with locally selected anchors (90% CI −0.004 to 0.217; anchors 1, 2, and 4), and −0.173 points with the original-cohort anchors (90% CI −0.289 to −0.058). For the comparison of 1,501 diagnosed clients reporting frequent sleep problems with 1,970 reporting less frequent problems, anchor purification yielded no eligible anchor items, so DTF could not be estimated (Supplementary Tables S9 and S15).

### Simulation of DIF Detection and DTF Interval Coverage

The simulation indicated that the item-level tests were less sensitive to the smaller uniform shifts than to the other simulated DIF conditions. At the original group sizes, 32% of affected items were detected in the small uniform-shift condition, corresponding to 0.206 points of true signed DTF. Detection was 100% in the large uniform-shift and slope-difference conditions. Nominal 90% CIs covered the true signed DTF in 16 to 19 of 20 replications per condition (Supplementary Table S11).

## Discussion

### Principal Findings

Across two cohorts of adults who completed an autism assessment and received psychotherapy through one telehealth practice, the findings supported comparable interpretation of GAD-7 totals by assessment outcome. Invariance constraints were not rejected in either full cohort, no item met the adjusted DIF criterion, and signed DTF was 0.04 and 0.07 points on the 0–21 scale, with 95% CIs extending to about 0.2 points. Diagnosed clients nevertheless scored 1.45 points higher in the original cohort and 1.05 points higher in the later cohort. In post hoc models, the difference in latent anxiety accounted for about 1.25 and 0.91 of those points and item functioning for 0.05 and 0.07 points. The models did not reproduce the remaining 0.15 and 0.08 points (Supplementary Table S14). These estimates depend on the anchor items and on a unidimensional model.

### Anxiety in Adults Assessed for Autism

Higher scores among diagnosed clients are consistent with evidence that anxiety is common among autistic adults. Pooled estimates of the current and lifetime prevalence of any anxiety disorder are 27% and 42%, respectively (Hollocks et al., 2019). In autistic youth, later diagnosis has been associated with greater anxious and depressive symptoms (Smith et al., 2024). Most clients in the present cohorts were women; population-based research in young adults has found a higher incidence of anxiety diagnoses among autistic females than autistic males (Martini et al., 2022). These studies provide context for the observed score differences, although differences in ascertainment and age limit direct comparisons. In the present models, most of the observed difference was associated with latent anxiety rather than differential item functioning.

The original-cohort difference was small (Hedges *g* = 0.26). Its magnitude was below the minimally important differences of 3 to 4 points estimated in other adult samples (Kroenke et al., 2019; Toussaint et al., 2020). These within-person change estimates provide context for the size of the group difference; they do not establish a threshold for its clinical importance. The comparison group also had substantial anxiety. Clients assessed but not diagnosed averaged 7.58 points, and 30.0% scored 10 or higher. Elevated anxiety symptoms were therefore present in both assessment groups.

### Agreement With Earlier Measurement Studies

Internal consistency (.89 to .90) was close to the pooled alpha of .91 for autistic adults without intellectual disability (Stanford et al., 2026). Robeson et al. (2024) reported intercept differences for nervousness, trouble relaxing, and feeling afraid in autistic and nonautistic college students grouped by self-report, and concluded that the GAD-7 appeared to capture anxiety accurately in autistic students. The present results extend the evidence to clinically assessed adults receiving psychotherapy, among whom none of these three items met the adjusted DIF criterion by assessment outcome. For feeling afraid, the unadjusted 90% CI excluded zero (−0.152 to −0.022 points), so a small difference of the kind Robeson et al. described cannot be excluded.

The exploratory subgroup results were also small. Among diagnosed clients, men and gender-diverse clients had higher expected scores on feeling afraid than women at the same latent anxiety level, by 0.06 to 0.15 points across cohorts. Earlier studies have reported full invariance across men and women seeking treatment for common mental health disorders (Saunders et al., 2023) and partial strong invariance across sex in young adults (Riglea et al., 2025). The original-cohort difference by race (+0.233 points for Black clients relative to White clients) was opposite in direction to a report in college students that Black women scored lower than White women at the same latent anxiety level (Whittington & Borgogna, 2025). The 90% CIs were wide, and the analyses did not adjust for other characteristics. These exploratory findings warrant replication with adjustment for potentially overlapping demographic characteristics.

### Total Score, Subscale, and the Worry Items

The seven items formed two strongly correlated factors (*r* = .849 in each later-cohort assessment group), but the somatic subscale offered little reliable information beyond the cognitive-emotional reference domain. In the original cohort, omega hierarchical for the total was .879 in diagnosed clients and .890 in clients assessed but not diagnosed. Corresponding omega hierarchical subscale estimates for the somatic domain were .195 and .175, indicating little subscale-specific reliable variance. Stochl et al. (2022) likewise supported sum scores in 22,362 adults in psychotherapy despite evidence of multidimensionality.

Uncontrollable worry and excessive worry contributed roughly three fifths of the estimated information in the original-cohort unidimensional models. Jordan et al. (2017) also found that the first four items, including trouble relaxing, discriminated best in primary care. They reported no departure from unidimensionality, in contrast to the two-factor result here. Two explanations for the prominence of the worry pair are possible. One is statistical. The two items are adjacent and similarly worded. Allowing their residuals to covary improved fit in the original diagnosed group and in models combining both assessment groups in each cohort. Positive local dependence can inflate discrimination estimates (Tuerlinckx & De Boeck, 2001). The slope of 5.35 for uncontrollable worry deserves caution, particularly because the original DTF model assumed local independence and used both items as anchors. The other explanation is substantive. Intolerance of uncertainty and repetitive negative thinking are prominent in autistic adults’ accounts of anxiety (Hwang et al., 2020; Roberts-Davis et al., 2026), and worry may be the part of that experience the GAD-7 captures best. The data cannot separate these explanations.

### Content Coverage and Self-Report

Evidence of comparable item functioning concerns the relationship between responses and the latent variable defined by the questionnaire. It does not establish that the items adequately cover autistic adults’ experiences of anxiety. Sensory processing differences have been associated with anxiety in autistic adults, both directly and through intolerance of uncertainty (Hwang et al., 2020; Riedelbauch et al., 2024), and qualitative studies describe sensory experiences as both a source and an expression of anxiety (Da Silva et al., 2025). The GAD-7 does not explicitly assess uncertainty-related, sensory, or social anxiety. Measures developed with autistic adults, such as the Anxiety Scale for Autism–Adults, include uncertainty, anxious arousal, and social components (Rodgers et al., 2020). Two clients with the same GAD-7 total can differ in anxiety that the questionnaire does not sample.

Difficulties identifying and describing internal states may also affect self-report. In one study, 47.3% of autistic females and 21.0% of autistic males met the cutoff for clinically relevant alexithymia, and difficulty identifying feelings was associated with anxiety severity (Oakley et al., 2022). DIF analyses compare respondents at the same latent level as defined by the items themselves. A difficulty identifying or labeling internal states that affected all seven items similarly in both groups could remain undetected by these comparisons. Establishing that GAD-7 totals mean the same thing clinically requires an external criterion, which this study lacked.

### Assessment Timing, Anchor Items, and the No-Record Comparison

Clients whose reports were dated on or before their first check-in were examined because they may have known their assessment outcome when they responded. In the original cohort, trouble relaxing showed DIF in this subset and the threshold invariance test was significant, but signed DTF changed from +0.233 to −0.063 points when the anchor items and the weighting changed together. Report dates do not establish when clients learned their assessment outcome. Clients with earlier reports had lower scores, and the proportion of clients assessed but not diagnosed whose report preceded the first check-in fell from 46.5% to 25.9% between cohorts. Selection into these subsets limits conclusions about the effect of knowing the assessment outcome.

The common-anchor sensitivity analysis yielded similar full-cohort estimates. Estimates with common anchors 2, 4, and 7 and uniform weighting differed from the primary estimates by less than 0.02 points. Every full-cohort estimate was within about 0.2 points of zero, against a standard error of measurement of about 1.7 points.

The largest estimate (+0.368 points, 95% CI 0.210 to 0.518) arose in the comparison with clients who had no assessment record. The interval excluded zero, but this group could include autistic clients who had not been assessed through the practice. The contrast may therefore reflect differences in care pathways as well as assessment status. Even this estimate was smaller than the post hoc benchmark of one response-category step on one item.

### Implications for Practice

The findings support use of the GAD-7 total to summarize self-reported anxiety in measurement-based care with adults assessed for autism, pending evidence on diagnostic cutoffs and responsiveness. Estimated differences in item functioning were small relative to the standard error of measurement, supporting comparison of totals by assessment outcome within this practice.

In the original cohort, the median total was 8 among diagnosed clients and 6 among clients assessed but not diagnosed (Table 2). These percentiles describe adults receiving psychotherapy at this practice and are not norms or cutoffs.

The findings favor interpretation of the total score over a separate somatic subscale. The somatic items showed little subscale-specific reliable variance, although individual responses may still inform clinical inquiry. Restlessness, irritability, and trouble relaxing may reflect anxiety, sleep difficulty, attention problems, or sensory discomfort. Autistic adults and adults with ADHD report poorer sleep than controls (Lugo et al., 2020), and the ADHD and sleep analyses here could not determine whether either affects item responses. Clarifying the context of an elevated item response may help distinguish these experiences.

Brief questions about uncertainty, sensory demands, and social situations, or a measure developed with autistic adults, can address anxiety the GAD-7 omits. For clients who find it hard to identify feelings, concrete examples and clinician inquiry can check whether a low score reflects low anxiety.

Cutoffs require population-specific validation. A score of 10 or above should prompt further assessment and should not be treated as a diagnosis. Against diagnostic interviews, pooled sensitivity and specificity for generalized anxiety disorder were .64 and .91 across cutoffs of 8 to 10 (10 in 28 of 35 studies; Aktürk et al., 2025). In a feasibility study of autistic adults, the mild-severity cutoff agreed best with best-estimate diagnosis of any anxiety disorder (Mournet et al., 2025). In these cohorts, totals distinguished clients with a treatment-plan anxiety code only slightly better than chance (AUCs .54 to .56). Treatment-plan codes reflect documentation and may have been informed by the questionnaire, limiting their usefulness as an external criterion for evaluating the GAD-7.

Interpretation of change scores requires separate evidence. This study concerned a single administration. Minimally important differences of 3 to 4 points come from samples not selected for autism (Kroenke et al., 2019; Toussaint et al., 2020), and responsiveness in autistic adults receiving psychotherapy was not tested.

GAD-7 and PHQ-9 totals correlated .71 to .74. In the companion analysis of these cohorts, a joint model with separate anxiety and depression factors fit better than a single distress factor (Author, 2026b). This finding supports considering the two totals together while recognizing their substantial overlap. An independent anxiety measure would show whether the GAD-7 converges more strongly with anxiety than with depression.

### Strengths and Limitations

Two nonoverlapping cohorts allowed the primary comparison to be repeated. Assessment outcomes were determined by clinicians using a structured protocol. Invariance testing and DTF analysis provided complementary evidence, and differences were expressed in GAD-7 points, which allows comparison with the standard error of measurement.

The comparison group limits what the results show about autism. Both primary groups sought an autism assessment, and 86%–88% of those with a documented outcome were diagnosed. Clients assessed but not diagnosed may share characteristics with diagnosed clients, and the results should not be read as a comparison of autistic and nonautistic adults. The practice’s agreement study relied largely on the same case materials for the clinician and the blinded reviewer. Classification errors unrelated to item responses could attenuate estimated group differences, favoring a conclusion of comparability.

Generalizability is limited. Both cohorts came from one practice, women formed the majority of each group, and participation required access to video psychotherapy and completion of electronic questionnaires. The records did not characterize intellectual disability, communication preferences, or support needs. Check-ins were optional, completion rates were unknown, the original cohort spanned a change in the administration schedule, and some first check-ins occurred after intake.

The measurement models have limits. The DTF estimates assume one dimension although two correlated factors fit better, and they depend on empirically selected anchors, which are sensitive to group size and to DIF among candidate items (Chen et al., 2023; Kopf et al., 2015). At the original group sizes, the simulation detected 32% of items with DIF corresponding to about 0.2 total-score points, and 20 replications per condition give imprecise estimates of detection and coverage. Nonsignificant DIF tests alone therefore provide limited evidence of comparability; the magnitude and uncertainty of the score differences also require consideration. Opposing item differences can cancel in signed DTF (Chalmers et al., 2016), and the upper bounds for unsigned DTF were 0.206 and 0.170 points. The study was not preregistered. The benchmark, the latent mean analyses, and the change from 90% to 95% intervals were post hoc, and no formal equivalence test was conducted. Age, race, gender, and ADHD were examined in separate comparisons, and their associations with item responses may overlap.

Independent anxiety measures and diagnostic interviews were unavailable, limiting evaluation of convergent and criterion validity. Content validity was not directly assessed, and the single-administration analyses do not establish temporal stability or responsiveness.

### Future Research

Future research should address the remaining gaps in clinical interpretation. A criterion study using a diagnostic interview and best-estimate diagnosis could evaluate cutoffs in autistic adults. A study pairing the GAD-7 with a measure developed with autistic adults, and with measures of alexithymia, sleep, and attention, could show what the total misses and what else contributes to the somatic items. Repeated administrations at known intervals with an independent indicator of change could evaluate stability and responsiveness. Each should include autistic adults with a wider range of communication and support needs and involve autistic adults in judging item content.

## Conclusion

In two cohorts of adults assessed for autism and participating in telehealth psychotherapy, the GAD-7 total was internally consistent, and the somatic subscale had little reliable variance of its own, which favors interpreting the total over subscale scores. Diagnosed clients scored 1.0 to 1.5 points higher than clients assessed but not diagnosed, while estimated differential test functioning stayed within about 0.2 points in both full cohorts. Under the fitted models, this gap is consistent with higher latent anxiety and little contribution from item functioning. Item-level results were less settled. The two worry items supplied about 60% of the model-based information in the original cohort, and exploratory analyses flagged trouble relaxing and feeling afraid in some comparisons but not others. Both items also showed intercept differences between autistic and nonautistic college students (Robeson et al., 2024), and neither identifies the source of distress, which for autistic adults may include uncertainty or sensory experiences (Hwang et al., 2020). The total can be used to summarize how much anxiety a client reports on these seven items, but more research is needed on clinical cutoffs, responsiveness to treatment, and whether the items capture anxiety as autistic adults experience it. Clinicians and payers who already collect the GAD-7 can continue to use the total, and an autism-specific anxiety measure may be worth adding when the source of distress matters.

## Data Availability

The clinical data analyzed in this study are not publicly available because they derive from electronic health records and contain sensitive health information. Access is restricted to protect client privacy and confidentiality and is subject to applicable organizational, ethical, and data-governance requirements. Analytic code used for data processing and statistical analyses is available from the corresponding author upon request.

## References

1. Aktürk, Z., Hapfelmeier, A., Fomenko, A., Dümmler, D., Eck, S., Olm, M., Gehrmann, J., von Schrottenberg, V., Rehder, R., Dawson, S., Löwe, B., Rücker, G., Schneider, A., & Linde, K. (2025). Generalized Anxiety Disorder 7-item (GAD-7) and 2-item (GAD-2) scales for detecting anxiety disorders in adults. Cochrane Database of Systematic Reviews, 3, Article CD015455. 10.1002/14651858.CD015455

2. Benjamini, Y., & Hochberg, Y. (1995). Controlling the false discovery rate: A practical and powerful approach to multiple testing. Journal of the Royal Statistical Society: Series B (Methodological), 57(1), 289–300. 10.1111/j.2517-6161.1995.tb02031.x

3. Chalmers, R. P. (2012). mirt: A multidimensional item response theory package for the R environment. Journal of Statistical Software, 48(6), 1–29. 10.18637/jss.v048.i06

4. Chalmers, R. P., Counsell, A., & Flora, D. B. (2016). It might not make a big DIF: Improved differential test functioning statistics that account for sampling variability. Educational and Psychological Measurement, 76(1), 114–140. 10.1177/0013164415584576

5. Chen, F. F. (2007). Sensitivity of goodness of fit indexes to lack of measurement invariance. Structural Equation Modeling: A Multidisciplinary Journal, 14(3), 464–504. 10.1080/10705510701301834

6. Chen, Y., Li, C., Ouyang, J., & Xu, G. (2023). DIF statistical inference without knowing anchoring items. Psychometrika, 88(4), 1097–1122. 10.1007/s11336-023-09930-9

7. Da Silva, A. B., Berry, E., Craig, S., & Doumas, M. (2025). A systematic review of autistic adults’ experiences of anxiety from a qualitative perspective. Journal of Autism and Developmental Disorders. Advance online publication. 10.1007/s10803-025-07025-1

8. DeLong, E. R., DeLong, D. M., & Clarke-Pearson, D. L. (1988). Comparing the areas under two or more correlated receiver operating characteristic curves: A nonparametric approach. Biometrics, 44(3), 837–845. 10.2307/2531595

9. Eid, M., Geiser, C., Koch, T., & Heene, M. (2017). Anomalous results in G-factor models: Explanations and alternatives. Psychological Methods, 22(3), 541–562. 10.1037/met0000083

10. Hollocks, M. J., Lerh, J. W., Magiati, I., Meiser-Stedman, R., & Brugha, T. S. (2019). Anxiety and depression in adults with autism spectrum disorder: A systematic review and meta-analysis. Psychological Medicine, 49(4), 559–572. 10.1017/S0033291718002283

11. Hwang, Y. I. J., Arnold, S., Srasuebkul, P., & Trollor, J. (2020). Understanding anxiety in adults on the autism spectrum: An investigation of its relationship with intolerance of uncertainty, sensory sensitivities and repetitive behaviours. Autism, 24(2), 411–422. 10.1177/1362361319868907

12. Jordan, P., Shedden-Mora, M. C., & Löwe, B. (2017). Psychometric analysis of the Generalized Anxiety Disorder scale (GAD-7) in primary care using modern item response theory. PLOS ONE, 12(8), Article e0182162. 10.1371/journal.pone.0182162

13. Jorgensen, T. D., Pornprasertmanit, S., Schoemann, A. M., & Rosseel, Y. (2026). *semTools: Useful tools for structural equation modeling* (Version 0.5-8) [R package]. https://CRAN.R-project.org/package=semTools

14. Kopf, J., Zeileis, A., & Strobl, C. (2015). Anchor selection strategies for DIF analysis: Review, assessment, and new approaches. Educational and Psychological Measurement, 75(1), 22–56. 10.1177/0013164414529792

15. Kroenke, K., Baye, F., & Lourens, S. G. (2019). Comparative responsiveness and minimally important difference of common anxiety measures. Medical Care, 57(11), 890–897. 10.1097/MLR.0000000000001185

16. Kroenke, K., Spitzer, R. L., & Williams, J. B. W. (2001). The PHQ-9: Validity of a brief depression severity measure. Journal of General Internal Medicine, 16(9), 606–613. 10.1046/j.1525-1497.2001.016009606.x

17. Lopez-Arvizu, C., & Muniz, J. (2026). Current options for the treatment of anxiety in adults with autism spectrum disorder. Expert Review of Neurotherapeutics, 26(4), 349–356. 10.1080/14737175.2026.2635445

18. Lugo, J., Fadeuilhe, C., Gisbert, L., Setien, I., Delgado, M., Corrales, M., Richarte, V., & Ramos-Quiroga, J. A. (2020). Sleep in adults with autism spectrum disorder and attention deficit/hyperactivity disorder: A systematic review and meta-analysis. European Neuropsychopharmacology, 38, 1–24. 10.1016/j.euroneuro.2020.07.004

19. Martini, M. I., Kuja-Halkola, R., Butwicka, A., Du Rietz, E., D’Onofrio, B. M., Happé, F., Kanina, A., Larsson, H., Lundström, S., Martin, J., Rosenqvist, M. A., Lichtenstein, P., & Taylor, M. J. (2022). Sex differences in mental health problems and psychiatric hospitalization in autistic young adults. JAMA Psychiatry, 79(12), 1188–1198. 10.1001/jamapsychiatry.2022.3475

20. Meade, A. W., & Wright, N. A. (2012). Solving the measurement invariance anchor item problem in item response theory. Journal of Applied Psychology, 97(5), 1016–1031. 10.1037/a0027934

21. Moreno, E., Muñoz-Navarro, R., Medrano, L. A., González-Blanch, C., Ruiz-Rodríguez, P., Limonero, J. T., Moretti, L. S., Cano-Vindel, A., & Moriana, J. A. (2019). Factorial invariance of a computerized version of the GAD-7 across various demographic groups and over time in primary care patients. Journal of Affective Disorders, 252, 114–121. 10.1016/j.jad.2019.04.032

22. Moriana, J. A., Jurado-González, F. J., García-Torres, F., Contreras, A., Muñoz-Navarro, R., González-Blanch, C., Medrano, L. A., Ruiz-Rodríguez, P., & Cano-Vindel, A. (2022). Exploring the structure of the GAD-7 scale in primary care patients with emotional disorders: A network analysis approach. Journal of Clinical Psychology, 78(2), 283–297. 10.1002/jclp.23217

23. Mournet, A. M., Lampinen, L. A., Pepa, L. A., Kukaj, G., Chu, B. C., & Bal, V. H. (2025). Measurement of anxiety and depression among autistic adults: Concordance between diagnostic and screening instruments in a feasibility study. Journal of Autism and Developmental Disorders. Advance online publication. 10.1007/s10803-025-07028-y

24. Oakley, B. F. M., Jones, E. J. H., Crawley, D., Charman, T., Buitelaar, J., Tillmann, J., Murphy, D. G., Loth, E., & the EU-AIMS LEAP Group. (2022). Alexithymia in autism: Cross-sectional and longitudinal associations with social-communication difficulties, anxiety and depression symptoms. Psychological Medicine, 52(8), 1458–1470. 10.1017/S0033291720003244

25. O’Connor, E. A., Henninger, M. L., Perdue, L. A., Coppola, E. L., Thomas, R., & Gaynes, B. N. (2023). Anxiety screening: Evidence report and systematic review for the U.S. Preventive Services Task Force. JAMA, 329(24), 2171–2184. 10.1001/jama.2023.6369

26. Park, S. H., Song, Y. J. C., Demetriou, E. A., Pepper, K. L., Thomas, E. E., Hickie, I. B., Cooper, C., Naismith, S. L., & Guastella, A. J. (2020). Validation of the 21-item Depression, Anxiety, and Stress Scales (DASS-21) in individuals with autism spectrum disorder. Psychiatry Research, 291, Article 113300. 10.1016/j.psychres.2020.113300

27. Revelle, W. (2026). psych: Procedures for psychological, psychometric, and personality research (Version 2.6.9) [R package]. https://CRAN.R-project.org/package=psych

28. Riedelbauch, S., Gaigg, S. B., Thiel, T., Roessner, V., & Ring, M. (2024). Examining a model of anxiety in autistic adults. Autism, 28(3), 565–579. 10.1177/13623613231177777

29. Riglea, T., Wellman, R. J., Sylvestre, M.-P., Sabiston, C., & O’Loughlin, J. (2025). Factor structure and measurement invariance of the GAD-7 across time, sex, and language in young adults. Journal of Affective Disorders, 375, 359–365. 10.1016/j.jad.2025.01.117

30. Roberts-Davis, R. J., Happé, F. G., & Lau-Zhu, A. (2026). Understanding autistic adults’ psychological experiences of anxiety problems: A qualitative interview study. Autism, 30, 2117–2129. 10.1177/13623613261455375

31. Robeson, M., Brasil, K. M., Adams, H. C., & Zlomke, K. R. (2024). Measuring depression and anxiety in autistic college students: A psychometric evaluation of the PHQ-9 and GAD-7. Autism, 28(11), 2793–2805. 10.1177/13623613241240183

32. Robin, X., Turck, N., Hainard, A., Tiberti, N., Lisacek, F., Sanchez, J.-C., & Müller, M. (2011). pROC: An open-source package for R and S+ to analyze and compare ROC curves. BMC Bioinformatics, 12, Article 77. 10.1186/1471-2105-12-77

33. Rodgers, J., Farquhar, K., Mason, D., Brice, S., Wigham, S., Ingham, B., Freeston, M., & Parr, J. R. (2020). Development and initial evaluation of the Anxiety Scale for Autism-Adults. Autism in Adulthood, 2(1), 24–33. 10.1089/aut.2019.0044

34. Rodriguez, A., Reise, S. P., & Haviland, M. G. (2016). Evaluating bifactor models: Calculating and interpreting statistical indices. Psychological Methods, 21(2), 137–150. 10.1037/met0000045

35. Rosseel, Y. (2012). lavaan: An R package for structural equation modeling. Journal of Statistical Software, 48(2), 1–36. 10.18637/jss.v048.i02

36. Saunders, R., Moinian, D., Stott, J., Delamain, H., Naqvi, S. A., Singh, S., Wheatley, J., Pilling, S., & Buckman, J. E. J. (2023). Measurement invariance of the PHQ-9 and GAD-7 across males and females seeking treatment for common mental health disorders. BMC Psychiatry, 23, Article 298. 10.1186/s12888-023-04804-x

37. Smith, J. V., McQuaid, G. A., Wallace, G. L., Neuhaus, E., Lopez, A., Ratto, A. B., Jack, A., Khuu, A., Webb, S. J., Verbalis, A., Pelphrey, K. A., & Kenworthy, L. (2024). Time is of the essence: Age at autism diagnosis, sex assigned at birth, and psychopathology. Autism, 28(11), 2909–2922. 10.1177/13623613241249878

38. Spitzer, R. L., Kroenke, K., Williams, J. B. W., & Löwe, B. (2006). A brief measure for assessing generalized anxiety disorder: The GAD-7. Archives of Internal Medicine, 166(10), 1092–1097. 10.1001/archinte.166.10.1092

39. Stanford, L., Welham, A., Banks, S., & Surtees, A. (2026). Internal consistency of self-report anxiety measures for autistic adults without intellectual disabilities: A systematic review and meta-analysis. Journal of Autism and Developmental Disorders. Advance online publication. 10.1007/s10803-026-07228-0

40. Stochl, J., Fried, E. I., Fritz, J., Croudace, T. J., Russo, D. A., Knight, C., Jones, P. B., & Perez, J. (2022). On dimensionality, measurement invariance, and suitability of sum scores for the PHQ-9 and the GAD-7. Assessment, 29(3), 355–366. 10.1177/1073191120976863

41. Terluin, B., Brouwers, E. P. M., Marchand, M. A. G., & de Vet, H. C. W. (2018). Assessing the equivalence of Web-based and paper-and-pencil questionnaires using differential item and test functioning (DIF and DTF) analysis: A case of the Four-Dimensional Symptom Questionnaire (4DSQ). Quality of Life Research, 27(5), 1191–1200. 10.1007/s11136-018-1816-5

42. Toussaint, A., Hüsing, P., Gumz, A., Wingenfeld, K., Härter, M., Schramm, E., & Löwe, B. (2020). Sensitivity to change and minimal clinically important difference of the 7-item Generalized Anxiety Disorder Questionnaire (GAD-7). Journal of Affective Disorders, 265, 395–401. 10.1016/j.jad.2020.01.032

43. Tuerlinckx, F., & De Boeck, P. (2001). The effect of ignoring item interactions on the estimated discrimination parameters in item response theory. Psychological Methods, 6(2), 181–195. 10.1037/1082-989X.6.2.181

44. Venables, W. N., & Ripley, B. D. (2002). *Modern applied statistics with S* (4th ed.). Springer. 10.1007/978-0-387-21706-2

45. Whittington, D. D., & Borgogna, N. C. (2025). Anxiety and depression screening across diverse populations: Testing measurement and structural invariance of the Generalized Anxiety Disorder–7 and Patient Health Questionnaire–9 across Black and White groups. Psychological Assessment, 37(12), 699–708. 10.1037/pas0001407

46. Williams, Z. J., Suzman, E., Bordman, S. L., Markfeld, J. E., Kaiser, S. M., Dunham, K. A., Zoltowski, A. R., Failla, M. D., Cascio, C. J., & Woynaroski, T. G. (2023). Characterizing interoceptive differences in autism: A systematic review and meta-analysis of case-control studies. Journal of Autism and Developmental Disorders, 53(3), 947–962. 10.1007/s10803-022-05656-2

47. Wu, H., & Estabrook, R. (2016). Identification of confirmatory factor analysis models of different levels of invariance for ordered categorical outcomes. Psychometrika, 81(4), 1014–1045. 10.1007/s11336-016-9506-0

48. Xia, Y., & Yang, Y. (2019). RMSEA, CFI, and TLI in structural equation modeling with ordered categorical data: The story they tell depends on the estimation methods. Behavior Research Methods, 51(1), 409–428. 10.3758/s13428-018-1055-2

