## Supplementary Materials for "Measuring Anxiety in Autistic Adults: Psychometric Performance and Measurement Invariance in the GAD-7"

**Supplementary Material**

**Table S1**

*Data Extraction and Reconciliation*

| **Stage or difference** | **Clients** | **Administrations** |
| --- | --- | --- |
| Historical extract | 5,099 | 13,562 |
| Interim extract before deduplication | 5,085 | 10,816 |
| Interim extract after deduplication | 5,085 | 10,787 |
| Analytic extract before same-day removal | 5,077 | 10,795 |
| Same-day repeats removed | 0 clients lost | 29 |
| Final analytic cohort | 5,077 | 10,766 |
| Primary first eligible check-in comparison | 3,471 diagnosed; 484 assessed but not diagnosed | 1 first eligible check-in per client |
| **Full-Cohort Estimate** | **Historical Extract** | **Analytic Extract** |
| GAD-7 alpha | .896 | .902 |
| GAD-7–PHQ-9 correlation | .709 | .720 |

**Table S2**

*Sensitivity to Response Pattern Exclusions*

| **Sample** | **Diagnosed n** | **Comparison n** | **Diagnosed α** | **Diagnosed IRT Reliability** | **Diagnosed M** | **Comparison M** |
| --- | --- | --- | --- | --- | --- | --- |
| All clients | 3471 | 484 | 0.901 | 0.905 | 9.03 | 7.58 |
| Flagged patterns excluded | 3091 | 437 | 0.897 | 0.899 | 8.59 | 7.22 |
| All-zero responses excluded | 3351 | 455 | 0.891 | 0.89 | 9.35 | 8.06 |

**Table S3**

*R and Package Versions*

| **R environment** | **Version** |
| --- | --- |
| R | 4.5.3 |
| lavaan | 0.7-3 |
| MASS | 7.3-65 |
| mirt | 1.48 |
| pROC | 1.19.0.1 |
| psych | 2.6.9 |
| semTools | 0.5-8 |
| splines | 4.5.3 |

**Table S4**

*Reliability, Factor Fit, and Parallel Analysis*

| **Measure** | **Original cohort** | **Later cohort** |
| --- | --- | --- |
| Diagnosed, raw alpha | 0.901 | 0.893 |
| Diagnosed, two-factor CFA fit (CFI / RMSEA / SRMR) | 0.997 / 0.075 / 0.023 | 0.997 / 0.068 / 0.022 |
| Diagnosed, one-factor CFA fit (CFI / RMSEA / SRMR) | 0.989 / 0.129 / 0.043 | 0.987 / 0.129 / 0.044 |
| Assessed but not diagnosed, raw alpha | 0.900 | 0.892 |
| Assessed but not diagnosed, two-factor CFA fit (CFI / RMSEA / SRMR) | 0.997 / 0.076 / 0.029 | 0.997 / 0.070 / 0.026 |
| Assessed but not diagnosed, one-factor CFA fit (CFI / RMSEA / SRMR) | 0.992 / 0.114 / 0.043 | 0.988 / 0.123 / 0.046 |
| Diagnosed men, raw alpha | .911 (n = 755) | — |
| Diagnosed, two-factor correlation (no item 2–3 residual covariance) | — | .849 |
| Assessed but not diagnosed, two-factor correlation (no item 2–3 residual covariance) | — | .849 |
| Diagnosed, bifactor-(S−1) ωH / somatic ωHS (cognitive-emotional reference) | .879 / .195 | — |
| Assessed but not diagnosed, bifactor-(S−1) ωH / somatic ωHS (cognitive-emotional reference) | .890 / .175 | — |
| Diagnosed, Kaiser–Meyer–Olkin / Bartlett p | .91 / < .001 | — |
| Assessed but not diagnosed, Kaiser–Meyer–Olkin / Bartlett p | .88 / < .001 | — |
| **Parallel Analysis (95th Percentile / Mean)** | **Original Cohort** | **Later Cohort** |
| Diagnosed, resampled marginals | 2 / 2 | — |
| Diagnosed, simulated normal data | 2 / 3 | — |
| Assessed but not diagnosed, resampled marginals | 2 / 2 | — |
| Assessed but not diagnosed, simulated normal data | 2 / 2 | — |

**Table S5**

*Ordinal Factor Model Fit*

| **Sample** | **Model** | **Scaled CFI** | **Scaled RMSEA** | **SRMR** |
| --- | --- | --- | --- | --- |
| Diagnosed | Two factors | 0.997 | 0.075 | 0.023 |
| Diagnosed | Two factors + item 2–3 residual covariance | 0.998 | 0.062 | 0.019 |
| Assessed but not diagnosed | Two factors | 0.997 | 0.076 | 0.029 |
| Assessed but not diagnosed | Two factors + item 2–3 residual covariance | 0.997 | 0.078 | 0.029 |
| Original pooled | One factor | .989 | .128 | .042 |
| Original pooled | Two factors | .997 | .074 | .023 |
| Original pooled | Two factors + item 2–3 residual covariance | .998 | .063 | .020 |
| Later pooled | One factor | .988 | .129 | .044 |
| Later pooled | Two factors | .997 | .068 | .022 |
| Later pooled | Two factors + item 2–3 residual covariance | .998 | .059 | .019 |

**Table S6**

*Item Parameters and Information*

| **Group** | **Item** | **Slope** | **Threshold 1** | **Threshold 2** | **Threshold 3** | **Information Share** |
| --- | --- | --- | --- | --- | --- | --- |
| Diagnosed | 1. Feeling nervous | 3.31 | −1.29 | 0.10 | 0.84 | 15.9% |
| Diagnosed | 2. Uncontrollable worry | 5.35 | −0.70 | 0.32 | 0.96 | 31.5% |
| Diagnosed | 3. Excessive worry | 4.97 | −0.89 | 0.22 | 0.89 | 28.3% |
| Diagnosed | 4. Trouble relaxing | 2.25 | −1.12 | 0.16 | 0.92 | 9.0% |
| Diagnosed | 5. Restlessness | 1.41 | −0.36 | 0.97 | 1.85 | 3.8% |
| Diagnosed | 6. Irritability | 1.48 | −1.38 | 0.46 | 1.41 | 4.3% |
| Diagnosed | 7. Feeling afraid | 2.07 | −0.31 | 0.82 | 1.58 | 7.3% |
| Assessed but not diagnosed | 1. Feeling nervous | 2.83 | −1.16 | 0.37 | 1.09 | 12.7% |
| Assessed but not diagnosed | 2. Uncontrollable worry | 6.23 | −0.42 | 0.61 | 1.23 | 35.0% |
| Assessed but not diagnosed | 3. Excessive worry | 5.22 | −0.64 | 0.52 | 1.09 | 28.2% |
| Assessed but not diagnosed | 4. Trouble relaxing | 2.26 | −0.74 | 0.58 | 1.25 | 9.0% |
| Assessed but not diagnosed | 5. Restlessness | 1.39 | −0.01 | 1.46 | 2.29 | 3.5% |
| Assessed but not diagnosed | 6. Irritability | 1.47 | −1.10 | 0.75 | 1.86 | 4.3% |
| Assessed but not diagnosed | 7. Feeling afraid | 2.07 | −0.15 | 0.98 | 1.68 | 7.3% |
| **Marginal Reliability** | **Estimate** | | | | | |
| Diagnosed | .909 | | | | | |
| Assessed but not diagnosed | .902 | | | | | |

**Table S7**

*Correlations and Discrimination of Recorded Anxiety Codes*

| **Group** | **Outcome or recorded code** | **n with code / total** | **AUC or Pearson r [95% CI]** |
| --- | --- | --- | --- |
| Diagnosed | GAD code F41.1 / all clients with codes | 1512 / 2951 | 0.557 [0.537, 0.578] |
| Diagnosed | GAD code F41.1 / earliest plan on or before first eligible check-in | 606 / 1078 | 0.559 [0.524, 0.593] |
| Diagnosed | any anxiety code / all clients with codes | 1752 / 2951 | 0.553 [0.532, 0.574] |
| Diagnosed | any anxiety code / earliest plan on or before first eligible check-in | 691 / 1078 | 0.573 [0.538, 0.608] |
| Assessed but not diagnosed | GAD code F41.1 / all clients with codes | 209 / 405 | 0.543 [0.487, 0.599] |
| Assessed but not diagnosed | GAD code F41.1 / earliest plan on or before first eligible check-in | 98 / 170 | 0.521 [0.433, 0.609] |
| Assessed but not diagnosed | any anxiety code / all clients with codes | 245 / 405 | 0.556 [0.499, 0.613] |
| Assessed but not diagnosed | any anxiety code / earliest plan on or before first eligible check-in | 111 / 170 | 0.534 [0.441, 0.626] |
| Diagnosed | PHQ-9 total | — | 0.707 [0.690, 0.723] |
| Assessed but not diagnosed | PHQ-9 total | — | 0.742 [0.699, 0.780] |
| Diagnosed | Coping rating | — | −0.547 [−0.570, −0.523] |
| Assessed but not diagnosed | Coping rating | — | −0.586 [−0.642, −0.525] |
| Diagnosed | Overall well-being | — | −0.441 [−0.467, −0.414] |
| Assessed but not diagnosed | Overall well-being | — | −0.375 [−0.449, −0.296] |

**Table S8**

*Ordinal Measurement Invariance*

| **Sample** | **Constraint** | **Original CFI / RMSEA** | **Orig. p** | **Later CFI / RMSEA** | **Later p** |
| --- | --- | --- | --- | --- | --- |
| Full cohort | configural | 0.9977 / 0.0635 | — | 0.9977 / 0.0593 | — |
| Full cohort | Thresholds | 0.9977 / 0.056 | .191 | 0.9978 / 0.0519 | .728 |
| Full cohort | metric | 0.9982 / 0.0459 | .731 | 0.9982 / 0.0429 | .821 |
| Full cohort | scalar | 0.9984 / 0.0404 | .398 | 0.9984 / 0.0385 | .066 |
| Full cohort | strict | 0.9987 / 0.0336 | .523 | 0.9986 / 0.0329 | .219 |
| Timing subset | configural | 0.9975 / 0.0675 | — | 0.9975 / 0.0636 | — |
| Timing subset | Thresholds | 0.9973 / 0.0616 | .015 | 0.9975 / 0.0557 | .465 |
| Timing subset | metric | 0.9978 / 0.0511 | .559 | 0.998 / 0.0457 | .607 |
| Timing subset | scalar | 0.998 / 0.0463 | .155 | 0.9983 / 0.04 | .675 |
| Timing subset | strict | 0.9982 / 0.0398 | .256 | 0.9986 / 0.0333 | .624 |

**Table S9**

*Differential Test Functioning*

Table 4 uses 95% CIs recalculated post hoc from the same draws as the 90% CIs. The original timing subset’s earlier 90% CI was 0.008 to 0.436 points.

| **Comparison** | **Group n** | **Anchor items** | **Signed Differential Test Functioning [CI]** | **Unsigned Differential Test Functioning [90% CI] or 95% Upper Bound** | **CI Level** |
| --- | --- | --- | --- | --- | --- |
| Original cohort: Diagnosed vs assessed but not diagnosed | 3,471 / 484 | 2 6 3 | +0.039 [−0.128, 0.204] | 0.050 [0.034, 0.206] | 95% |
| Original cohort: Diagnosed vs no assessment record | 3,471 / 572 | 1 2 7 | +0.368 [0.210, 0.518] | 0.368 [0.240, 0.492] | 95% |
| Original cohort: Diagnosed plus prior assessment vs assessed but not diagnosed | 3,512 / 484 | 2 6 3 | 0.039 [−0.104, 0.179] | 0.050 [0.033, 0.209] | 90% |
| Original cohort: Broader ascertainment vs assessed but not diagnosed | 4,591 / 484 | 6 2 5 | −0.095 [−0.242, 0.052] | 0.095 [0.052, 0.249] | 90% |
| Original cohort: Men vs women | 755 / 2,167 | 3 2 4 | 0.173 [0.054, 0.295] | 0.178 [0.080, 0.302] | 90% |
| Original cohort: Gender-diverse vs women | 424 / 2,167 | 6 1 3 | 0.210 [0.055, 0.364] | 0.210 [0.099, 0.367] | 90% |
| Original cohort: Under 35 vs 35+ | 1,629 / 1,841 | 7 5 6 | −0.235 [−0.382, −0.090] | 0.235 [0.103, 0.382] | 90% |
| Original cohort: Black vs White | 331 / 2,443 | 4 7 5 | 0.233 [0.014, 0.460] | 0.250 [0.124, 0.480] | 90% |
| Original cohort: Multiple races vs White | 213 / 2,443 | 6 5 3 | −0.221 [−0.432, −0.003] | 0.234 [0.105, 0.448] | 90% |
| Original cohort: ADHD code vs none | 551 / 2,400 | 6 3 5 | −0.147 [−0.288, −0.010] | 0.158 [0.073, 0.298] | 90% |
| Original cohort: Assessment outcome by first eligible check-in | 2,047 / 225 | 1 7 3 | +0.233 [−0.035, 0.480] | 0.241 [0.135, 0.444] | 95% |
| Original cohort: Depressive/dysthymia code vs none | 978 / 1,973 | 3 5 2 | 0.075 [−0.028, 0.180] | 0.081 [0.038, 0.198] | 90% |
| Later cohort: Men vs women | — | Selected: 1, 4, 6 | 0.091 [−0.010, 0.192] | 0.214 | 90% |
| Later cohort: Men vs women | — | Original-cohort anchors applied to later cohort: 2, 3, 4 | 0.237 [0.153, 0.318] | 0.322 | 90% |
| Later cohort: Gender-diverse vs women | — | Selected: 1, 2, 4 | 0.161 [0.055, 0.271] | 0.296 | 90% |
| Later cohort: Gender-diverse vs women | — | Original-cohort anchors applied to later cohort: 1, 3, 6 | 0.205 [0.095, 0.314] | 0.314 | 90% |
| Later cohort: ADHD code present vs absent | — | Selected: 1, 2, 4 | 0.108 [−0.004, 0.217] | 0.222 | 90% |
| Later cohort: ADHD code present vs absent | — | Original-cohort anchors applied to later cohort: 3, 5, 6 | −0.173 [−0.289, −0.058] | 0.290 | 90% |
| Later full cohort | 7,406 / 1,194 | 2, 4, 7 | +0.069 [−0.039, 0.174] | 0.080 [0.044, 0.170] | 95% |
| Original timing subset (earlier CI) | 2,047 / 225 | 1, 3, 7 | +0.233 [0.008, 0.436] | — | 90% |

**Table S10**

*Differential Item Functioning*

Adjusted p values are from item-level likelihood-ratio tests. The 90% CIs describe differences in expected item scores.

| **Contrast** | **Item** | **Signed points [90% CI]** | **Benjamini–Hochberg Adjusted p** |
| --- | --- | --- | --- |
| Original assessment comparison Anchors 2, 3, 6 | 7 | -0.087 [-0.152, -0.022] | .357 |
| Men vs women Anchors 2, 3, 4 | 7 | +0.131 [+0.079, +0.183] | .013 |
| Gender-diverse vs women Anchors 1, 3, 6 | 7 | +0.149 [+0.085, +0.214] | .0049 |
| Assessment report available by first eligible check-in | 4 | +0.172 [+0.079, +0.260] | .015 |
| Men vs women (later cohort) Anchors 1, 4, 6 | 3 Excessive worry | −0.030 [−0.062, 0.002] | 0.027 |
| Men vs women (later cohort) Anchors 1, 4, 6 | 5 Restlessness | 0.104 [0.062, 0.147] | <.001 |
| Men vs women (later cohort) Anchors 1, 4, 6 | 7 Feeling afraid | 0.056 [0.017, 0.095] | 0.009 |
| Gender-diverse vs women (later cohort) Anchors 1, 2, 4 | 7 Feeling afraid | 0.123 [0.077, 0.171] | 0.002 |
| Under 35 vs 35 or older | 1 | — | .0093 |
| Under 35 vs 35 or older | 4 | — | .023 |
| Later assessment-outcome comparison | 1 | — | .481 |
| Later assessment-outcome comparison | 2 | — | .550 |
| Later assessment-outcome comparison | 3 | — | .172 |
| Later assessment-outcome comparison | 4 | — | .550 |
| Later assessment-outcome comparison | 5 | — | .135 |
| Later assessment-outcome comparison | 6 | — | .481 |
| Later assessment-outcome comparison | 7 | — | .607 |

**Table S11**

*DIF Simulation*

| **Scenario** | **Datasets** | **True Signed Differential Test Functioning** | **Item DIF Detection Rate** | **90% CI Coverage** |
| --- | --- | --- | --- | --- |
| null | 20 | 0 | — | 0.95 |
| Small uniform shifts | 20 | 0.206 | 0.32 | 0.8 |
| Large uniform shifts | 20 | 0.477 | 1 | 0.85 |
| slope | 20 | 0.048 | 1 | 0.9 |

**Table S12**

*Item 7 by Rest Score*

| **Contrast** | **Rest score** | **Risk difference [95% CI]** | **Ordinal expected points [95% CI]** |
| --- | --- | --- | --- |
| Diagnosed vs assessed but not diagnosed | 3 | −0.039 [−0.101, 0.018] | −0.033 [−0.104, 0.032] |
| Diagnosed vs assessed but not diagnosed | 9 | −0.01 [−0.069, 0.053] | −0.109 [−0.203, −0.017] |
| Diagnosed vs assessed but not diagnosed | 15 | 0.006 [−0.026, 0.053] | −0.168 [−0.338, 0.013] |
| Men vs women within diagnosed clients | 3 | 0.035 [−0.019, 0.092] | 0.051 [−0.009, 0.115] |
| Men vs women within diagnosed clients | 9 | 0.066 [0.015, 0.115] | 0.149 [0.072, 0.225] |
| Men vs women within diagnosed clients | 15 | 0.027 [−0.004, 0.053] | 0.217 [0.08, 0.354] |
| Gender-diverse vs women within diagnosed clients | 3 | 0.098 [0.018, 0.182] | 0.142 [0.053, 0.24] |
| Gender-diverse vs women within diagnosed clients | 9 | 0.112 [0.051, 0.165] | 0.185 [0.097, 0.277] |
| Gender-diverse vs women within diagnosed clients | 15 | 0.035 [−0.003, 0.063] | 0.135 [−0.032, 0.298] |
| ADHD code yes vs no (Tier A, codes available) | 3 | 0.016 [−0.046, 0.083] | 0.02 [−0.045, 0.093] |
| ADHD code yes vs no (Tier A, codes available) | 9 | 0.057 [−0.001, 0.108] | −0.021 [−0.099, 0.06] |
| ADHD code yes vs no (Tier A, codes available) | 15 | 0.023 [−0.008, 0.045] | −0.087 [−0.241, 0.065] |

**Table S13**

*Timing Subsample*

| **Cohort** | **Diagnosed** | **Assessed but not diagnosed** | **Mean total, diagnosed / comparison** | **Proportional OR [95% CI]** |
| --- | --- | --- | --- | --- |
| Original | 2,047 / 3,471 (59.0%) | 225 / 484 (46.5%) | 8.48 / 6.60 | 1.80 [1.42, 2.28] |
| Later | 3,358 / 7,406 (45.3%) | 309 / 1,194 (25.9%) | 8.83 / 7.69 | 1.45 [1.19, 1.78] |

**Table S14**

*Common Anchors and Model-Implied Score Differences*

*A. Anchors 2, 4, and 7 With Uniform Weighting Over 500 θ Values (−3 to 3)*

| **Cohort** | **Sample** | **n, diagnosed / comparison** | **Signed Differential Test Functioning (Points)** |
| --- | --- | --- | --- |
| Original | Full | 3,471 / 484 | +0.056 |
| Original | Timing subset | 2,047 / 225 | −0.063 |
| Later | Full | 7,406 / 1,194 | +0.070 |
| Later | Timing subset | 3,358 / 309 | +0.111 |
| ***B. Full-Cohort Model*** | | | |
| **Quantity** | **Unit** | **Original Cohort** | **Later Cohort** |
| Latent mean difference | SD Units of the Assessed but Not Diagnosed Group [95% CI] | 0.245 [0.154, 0.337] | 0.177 [0.108, 0.247] |
| Observed gap | Points | 1.45 | 1.05 |
| Latent distribution component | Points | 1.25 | 0.91 |
| Item-functioning component | Points (diagnosed-group weighting) | 0.05 | 0.07 |
| Observed minus model-implied gap | Points (unrounded calculation) | 0.15 | 0.08 |

**Table S15**

*Sleep and Treatment-Plan Code Comparisons*

| **Comparison** | **Group n** | **Final anchors** | **Differential Test Functioning** |
| --- | --- | --- | --- |
| Depressive/dysthymia code present vs absent | 978 / 1,973 | 2, 3, 5 | Estimated (4,000 draws) |
| PHQ-9 sleep item 2–3 vs 0–1 | 1,501 / 1,970 | None eligible | No eligible anchors |
